# Erythrocyte delta-6 desaturase index and PREVENT-predicted 10-year heart failure risk: NHANES 2021-2023

**DOI:** 10.64898/2026.12.11.26370286

**Authors:** Bodong Yu, Ziqian Cheng, Guanzhi Chen, Qin Xu, Zhenhao Zhang, Ligang Ding

**Affiliations:** Cardiac Arrhythmia Center, Fuwai Hospital, National Center for Cardiovascular Diseases, Chinese Academy of Medical Sciences and Peking Union Medical College, Beijing, China; China-Japan Friendship Hospital (Institute of Clinical Medical Sciences), Chinese Academy of Medical Sciences & Peking Union Medical College, Beijing, China

**Keywords:** erythrocyte fatty acids, delta-6 desaturase, heart failure, PREVENT, NHANES

## Abstract

**Background:** The association between the erythrocyte delta-6 desaturase (D6D) index, a marker of fatty acid metabolism, and calculated heart failure (HF) risk remains unclear.

**Methods:** We conducted a cross-sectional analysis of 3,831 adults aged 30-79 years without prevalent cardiovascular disease in the National Health and Nutrition Examination Survey (NHANES), August 2021-August 2023. The erythrocyte D6D index was the ratio of dihomo-γ-linolenic acid (DGLA) to linoleic acid (LA).

Ten-year HF risk was estimated using the Predicting Risk of Cardiovascular Disease EVENTs (PREVENT) base equations. Survey-weighted linear regression and restricted cubic splines were used to assess associations of ln(D6D) with logit-transformed risk, with adjustment for age, sex, race and ethnicity, education, poverty-to-income ratio, alcohol use, and physical activity.

**Results:** The survey-weighted mean age was 51.2 years, and 52% were women. After adjustment, each 1-unit increase in ln(D6D) was associated with higher logit-transformed predicted risk (β=0.31; 95% CI, 0.19-0.42; P<0.001). Compared with the lowest quartile, the highest D6D quartile had higher logit-transformed risk (β=0.18; 95% CI, 0.11-0.26; P for trend<0.001). The corresponding adjusted difference on the untransformed risk scale was 0.32 percentage points (95% CI, 0.004-0.63). There was no statistical evidence of nonlinearity (P=0.514). Higher DGLA and lower LA were each associated with higher predicted risk. Additional adjustment for high-sensitivity C-reactive protein (hsCRP) reduced the D6D coefficient to 0.14 (95% CI, 0.03-0.24).

**Conclusions:** Higher erythrocyte DGLA/LA was associated with higher PREVENT-predicted 10-year HF risk. Prospective studies with observed HF events are needed to determine its prognostic value beyond established risk factors.

## Introduction

In the Framingham Study, residual lifetime risk of heart failure (HF) at age 50 years exceeded 20% in both women and men during 1990-2014, highlighting the importance of prevention before clinical disease develops [1]. The PREVENT equations from the American Heart Association (AHA) incorporate cardiovascular, metabolic, and kidney characteristics into sex-specific models to estimate 10-year HF risk in adults aged 30-79 years without known cardiovascular disease (CVD) [2].

External validation across multiple United States (US) health systems supported the performance of the HF equation [3]. PREVENT therefore provides a method for examining how markers of fatty acid metabolism relate to a calculated clinical HF risk.

Delta-6 desaturase (D6D) participates in the biosynthesis of long-chain polyunsaturated fatty acids (PUFAs). The ratio of dihomo-γ-linolenic acid (DGLA; 20:3n-6) to linoleic acid (LA; 18:2n-6) is an indirect index of D6D-related fatty acid metabolism in population studies [4–6]. Higher DGLA/LA in serum phospholipids and adipose tissue has been associated with obesity and insulin resistance [5]. In erythrocytes, the same ratio has been associated with subsequent worsening of glycemia [6]. Among patients with stable systolic HF, those with metabolic syndrome had higher plasma phospholipid DGLA/LA than those without metabolic syndrome [4]. Experimental studies have reported altered myocardial PUFA composition in human dilated cardiomyopathy and attenuation of cardiac remodeling and contractile dysfunction after D6D inhibition in rat models [7].

Erythrocyte measurements provide an objective assessment of membrane fatty acid composition [8]. The Atherosclerosis Risk in Communities (ARIC) Study evaluated plasma fatty acid profiles and desaturase indices in relation to incident HF [9]. In the Physicians’ Health Study (PHS), total plasma n-6 PUFAs were not clearly associated with incident HF [10]. A recent NHANES analysis found associations between erythrocyte fatty acid compositional patterns, including a pattern related to desaturation, and cardiovascular-kidney-metabolic (CKM) stage burden [11]. The individual components of DGLA/LA also warrant analysis because higher LA biomarkers have been associated with lower CVD risk in pooled prospective studies [12]. How the erythrocyte ratio and its components relate to PREVENT-predicted HF risk remains unclear.

We examined the association between erythrocyte DGLA/LA and PREVENT-predicted 10-year HF risk in adults aged 30-79 years without prevalent CVD using survey-weighted cross-sectional data from NHANES August 2021-August 2023. We also analyzed DGLA and LA separately and evaluated selected secondary fatty acid indices. Exploratory analyses assessed subgroup differences and changes in the D6D association after additional adjustment for hsCRP. We hypothesized that higher erythrocyte DGLA/LA would be associated with greater calculated HF risk.

## Methods

### Study design and population

We used data from the NHANES August 2021-August 2023 cycle for this cross-sectional analysis. NHANES uses a stratified, multistage probability sampling design to assess the health and nutritional status of the civilian, noninstitutionalized US population. We linked publicly available demographic, questionnaire, examination, and laboratory files using the unique participant identifier.

Among 11,933 participants, we sequentially excluded those outside the age range of 30-79 years (n=5,553), pregnant participants (n=22), those with diagnosed CVD (n=791), those without the required survey weight (n=1,340), and those with missing data on the primary exposure or outcome (n=396). The final analytic sample comprised 3,831 participants (Figure 1). Prevalent CVD was defined as a positive response (code 1) to any of MCQ160B, MCQ160C, MCQ160D, MCQ160E, or MCQ160F, indicating a self-reported history of clinician-diagnosed congestive HF, coronary heart disease, angina, myocardial infarction, or stroke, respectively.

**Figure 1.**
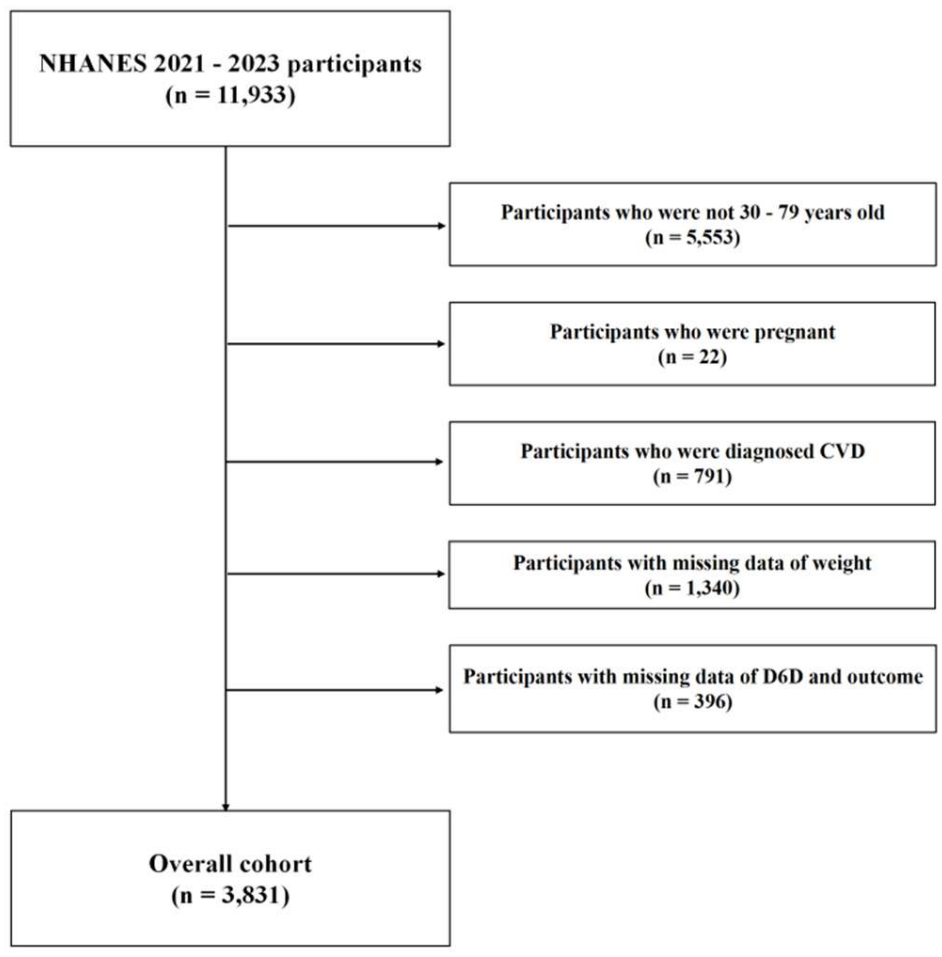
Flow diagram of study participant selection Abbreviations: CVD, cardiovascular disease; D6D, delta-6 desaturase; NHANES, National Health and Nutrition Examination Survey.

### Erythrocyte fatty acids and desaturase indices

Fatty acids were measured in washed erythrocytes using gas chromatography coupled with electron capture negative ion mass spectrometry according to the NHANES laboratory protocol. Individual fatty acids were reported as weight percentages of total measured erythrocyte fatty acids.

The primary exposure was the erythrocyte D6D index, calculated as the ratio of DGLA (20:3n-6) to LA (18:2n-6). We analyzed the natural logarithm of this index.

Secondary exposures included the delta-5 desaturase (D5D) index, calculated as arachidonic acid (20:4n-6)/DGLA. We calculated the stearoyl-coenzyme A desaturase (SCD) indices for 16-carbon fatty acids (SCD16) and 18-carbon fatty acids (SCD18) as palmitoleic acid (16:1n-7)/palmitic acid (16:0) and oleic acid (18:1n-9)/stearic acid (18:0), respectively. The omega-3 index was the sum of the erythrocyte eicosapentaenoic acid (EPA) and docosahexaenoic acid (DHA) percentages. For continuous analyses, D5D, SCD16, and SCD18 were natural log transformed, and the omega-3 index was analyzed per 1 percentage point increase. All five indices were also analyzed in survey-weighted quartiles, with Q1 as the reference category. Quartile cutoffs are provided in Table S12.

### PREVENT-predicted cardiovascular risk

The primary outcome was predicted 10-year HF risk, estimated using the AHA PREVENT base equations implemented in the preventr package in R. We estimated the secondary outcomes, predicted 10-year risks of total CVD and atherosclerotic cardiovascular disease (ASCVD), using the corresponding PREVENT base equations.

Risk estimates were presented as percentages for descriptive analyses. For the primary regression analyses, probabilities on the 0-1 scale were logit-transformed. Regression coefficients represent differences in logit-transformed predicted risk.

## Covariates

Covariates in the primary models were age, sex, race and ethnicity, educational attainment, family poverty-to-income ratio (PIR), alcohol use, and physical activity. Race and ethnicity were categorized as non-Hispanic White, Mexican American, non-Hispanic Black, other Hispanic, or other race. Educational attainment was categorized as less than high school or high school and above. Alcohol use was categorized as never, former, or current. Physical activity was expressed in metabolic equivalent (MET) minutes per week and modeled as ln(MET+1). Age and PIR were modeled as continuous variables.

We considered PREVENT components when selecting covariates and used baseline comparisons across D6D quartiles as supporting information (Supplementary Methods). Most cardiometabolic inputs to PREVENT were not added as covariates in the primary models. Age and sex were retained, and smoking was added in a sensitivity analysis.

Additional characteristics included marital status, smoking status, body mass index (BMI), blood pressure, glycated hemoglobin, lipid profile, hsCRP, estimated glomerular filtration rate (eGFR), urinary albumin-to-creatinine ratio, medication use, and diabetes. Marital status was categorized as married or living with a partner versus neither, and smoking status as never, former, or current. Marital status, smoking, and hsCRP were added separately as covariates in sensitivity analyses. Diabetes was defined as a positive response (code 1) to any of DIQ010 (self-reported clinician-diagnosed diabetes), DIQ050 (current insulin use), or DIQ070 (current use of oral glucose-lowering medication), or an HbA1c level >6.5% (LBXGH). Missing values in covariates and fatty acid variables needed for secondary exposure analyses were imputed using the missForest package in R. Figure S1 shows the number and percentage of missing values for each variable before imputation.

### Statistical analysis

Descriptive and regression analyses accounted for the NHANES complex survey design using the two-year phlebotomy weight (WTPH2YR), strata, and primary sampling units. The survey design included 15 strata and 30 primary sampling units, yielding 15 design degrees of freedom. We summarized continuous characteristics as survey-weighted means and standard deviations (SDs), and categorical characteristics as unweighted counts and survey-weighted percentages. Differences across D6D quartiles were assessed using design-based Kruskal-Wallis tests for continuous variables and Rao-Scott-adjusted Pearson χ² tests for categorical variables.

We fitted survey-weighted linear regression models with a Gaussian family and identity link to examine associations with logit-transformed PREVENT-HF risk and reported β coefficients with 95% confidence intervals (CIs). Model 1 was unadjusted. Model 2 adjusted for age, sex, and race and ethnicity. Model 3 additionally adjusted for education, PIR, alcohol use, and ln(MET+1). Restricted cubic splines (RCS) with three knots at the 10th, 50th, and 90th percentiles were fitted within Model 3 to assess the dose-response association. Trends across quartiles were assessed by entering the quartile-specific median exposure value as a continuous term in each model.

Each sensitivity model added one covariate to Model 3: marital status, smoking status, or ln(hsCRP+1). We also repeated the analyses using untransformed PREVENT-HF risk, expressing coefficients as percentage point differences. The same three models were used to assess associations with logit-transformed PREVENT total CVD and ASCVD risks.

Subgroup analyses examined associations of ln(D6D) with logit-transformed PREVENT-HF risk by age (<60 or ≥60 years), sex, BMI (<30 or ≥30 kg/m²), and diabetes status. We assessed effect modification using interaction terms between the exposure and each subgroup variable in survey-weighted models. Subgroup and interaction findings were treated as exploratory.

We first modeled ln(DGLA) and ln(LA) separately with the Model 3 covariates, then included both components in a mutually adjusted model. Exploratory analyses evaluated D5D, SCD16, SCD18, and the omega-3 index using the same three models. We used the Benjamini-Hochberg procedure to control the false discovery rate (FDR) across the four continuous secondary exposure tests in Model 3. Exploratory spline analyses were also conducted for secondary exposures.

Exploratory mediation analysis used weighted linear models adjusted for Model 3 covariates, with ln(hsCRP+1) as the mediator and logit-transformed PREVENT-HF risk as the outcome (Supplementary Methods). The exposure contrast was an increase in ln(D6D) from its survey-weighted 25th to 75th percentile. Percentile 95% CIs were obtained from 5,000 nonparametric bootstrap resamples without accounting for survey strata or clustering (Figure S4).

Analyses were conducted in R 4.5.0. Tests were two-sided, with P<0.05 as the nominal significance threshold.

## Results

### Baseline characteristics

The analytic sample included 3,831 participants, with a survey-weighted mean age of 51.20 years (SD, 13.43); women accounted for 52% of the weighted population (Table 1). Across increasing quartiles of the erythrocyte D6D index, participants had higher mean BMI, systolic and diastolic blood pressure, and hsCRP, and lower high-density lipoprotein cholesterol (HDL-C). Mean BMI increased from 28.54 kg/m² in Q1 to 31.06 kg/m² in Q4, and mean HDL-C decreased from 1.48 to 1.34 mmol/L (both P<0.001). The weighted mean PREVENT-predicted 10-year HF risk was 3.69% overall and increased from 3.47% in Q1 to 3.89% in Q4 (P=0.032).

**Table 1.**
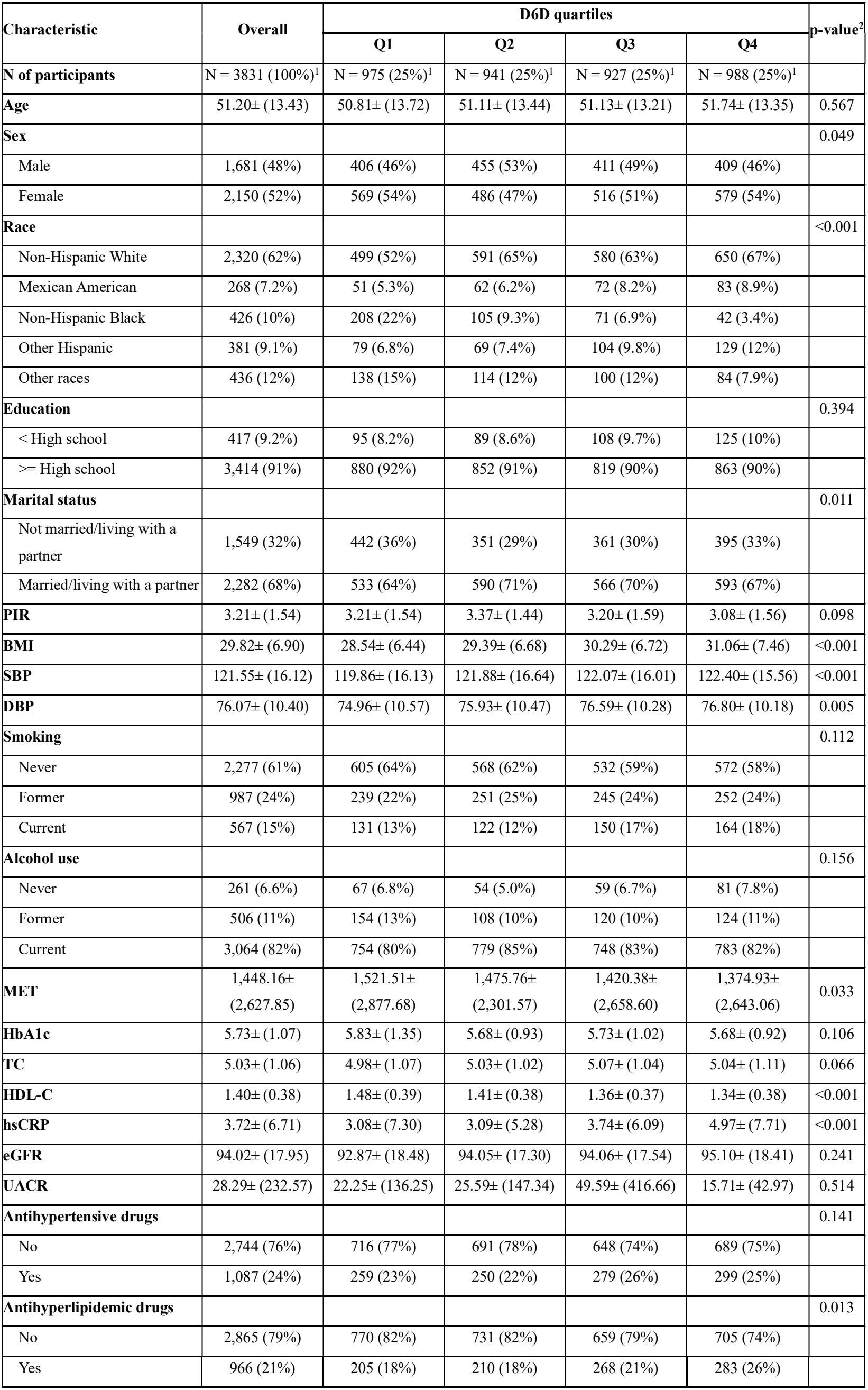
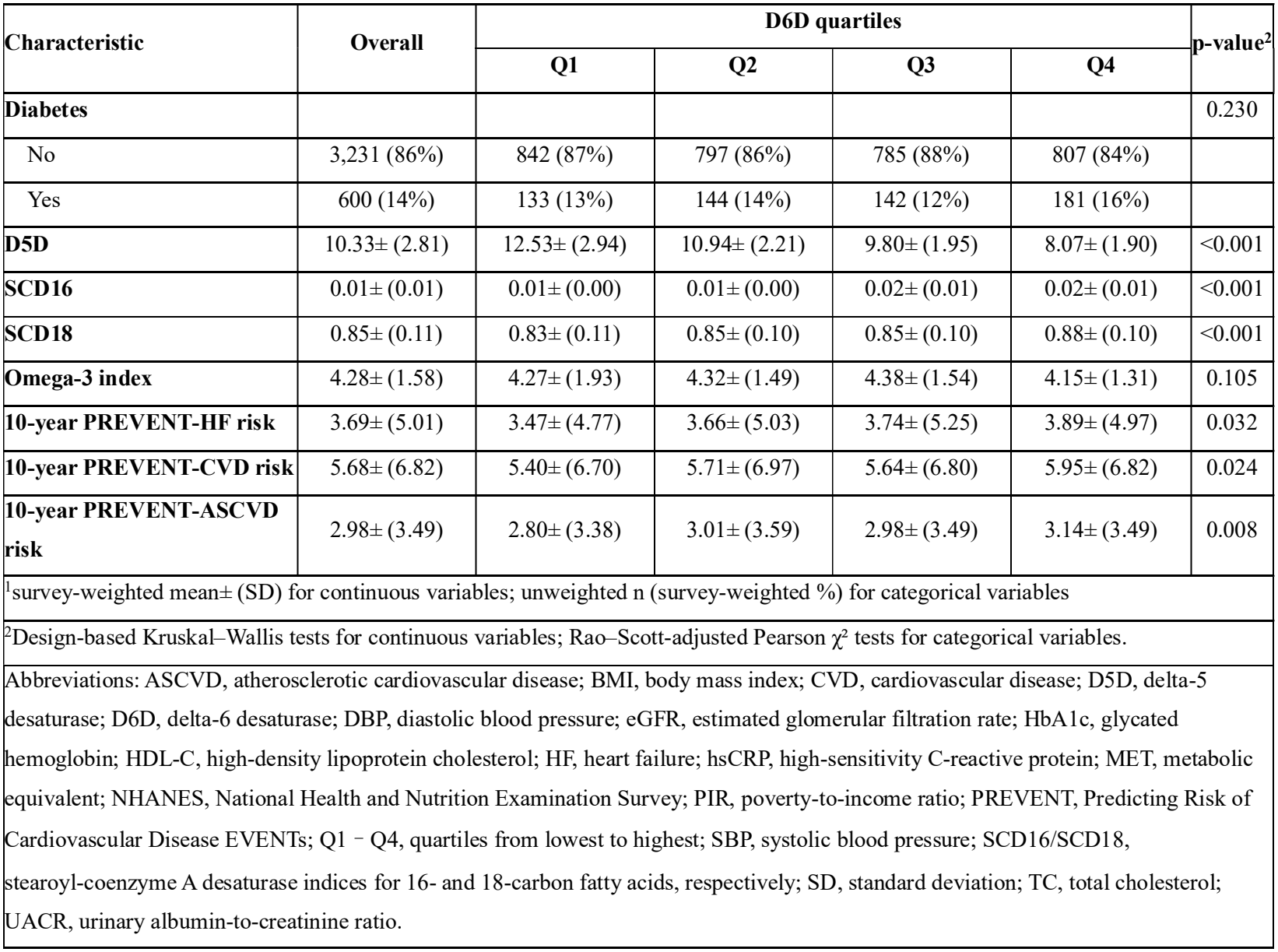
Participant characteristics by erythrocyte D6D quartile.

| **Characteristic** | **Overall** | **D6D quartiles** |  |  |  | **p-value<sup>2</sup>** |
|  |  | **Q1** | **Q2** | **Q3** | **Q4** |  |
|---|---|---|---|---|---|---|
| **N of participants** | N = 3831 (100%)<sup>1</sup> | N = 975 (25%)<sup>1</sup> | N = 941 (25%)<sup>1</sup> | N = 927 (25%)<sup>1</sup> | N = 988 (25%)<sup>1</sup> |  |
| **Age** | 51.20± (13.43) | 50.81± (13.72) | 51.11± (13.44) | 51.13± (13.21) | 51.74± (13.35) | 0.567 |
| **Sex** |  |  |  |  |  | 0.049 |
| Male | 1,681 (48%) | 406 (46%) | 455 (53%) | 411 (49%) | 409 (46%) |  |
| Female | 2,150 (52%) | 569 (54%) | 486 (47%) | 516 (51%) | 579 (54%) |  |
| **Race** |  |  |  |  |  | <0.001 |
| Non-Hispanic White | 2,320 (62%) | 499 (52%) | 591 (65%) | 580 (63%) | 650 (67%) |  |
| Mexican American | 268 (7.2%) | 51 (5.3%) | 62 (6.2%) | 72 (8.2%) | 83 (8.9%) |  |
| Non-Hispanic Black | 426 (10%) | 208 (22%) | 105 (9.3%) | 71 (6.9%) | 42 (3.4%) |  |
| Other Hispanic | 381 (9.1%) | 79 (6.8%) | 69 (7.4%) | 104 (9.8%) | 129 (12%) |  |
| Other races | 436 (12%) | 138 (15%) | 114 (12%) | 100 (12%) | 84 (7.9%) |  |
| **Education** |  |  |  |  |  | 0.394 |
| < High school | 417 (9.2%) | 95 (8.2%) | 89 (8.6%) | 108 (9.7%) | 125 (10%) |  |
| >= High school | 3,414 (91%) | 880 (92%) | 852 (91%) | 819 (90%) | 863 (90%) |  |
| **Marital status** |  |  |  |  |  | 0.011 |
| Not married/living with a partner | 1,549 (32%) | 442 (36%) | 351 (29%) | 361 (30%) | 395 (33%) |  |
| Married/living with a partner | 2,282 (68%) | 533 (64%) | 590 (71%) | 566 (70%) | 593 (67%) |  |
| **PIR** | 3.21± (1.54) | 3.21± (1.54) | 3.37± (1.44) | 3.20± (1.59) | 3.08± (1.56) | 0.098 |
| **BMI** | 29.82± (6.90) | 28.54± (6.44) | 29.39± (6.68) | 30.29± (6.72) | 31.06± (7.46) | <0.001 |
| **SBP** | 121.55± (16.12) | 119.86± (16.13) | 121.88± (16.64) | 122.07± (16.01) | 122.40± (15.56) | <0.001 |
| **DBP** | 76.07± (10.40) | 74.96± (10.57) | 75.93± (10.47) | 76.59± (10.28) | 76.80± (10.18) | 0.005 |
| **Smoking** |  |  |  |  |  | 0.112 |
| Never | 2,277 (61%) | 605 (64%) | 568 (62%) | 532 (59%) | 572 (58%) |  |
| Former | 987 (24%) | 239 (22%) | 251 (25%) | 245 (24%) | 252 (24%) |  |
| Current | 567 (15%) | 131 (13%) | 122 (12%) | 150 (17%) | 164 (18%) |  |
| **Alcohol use** |  |  |  |  |  | 0.156 |
| Never | 261 (6.6%) | 67 (6.8%) | 54 (5.0%) | 59 (6.7%) | 81 (7.8%) |  |
| Former | 506 (11%) | 154 (13%) | 108 (10%) | 120 (10%) | 124 (11%) |  |
| Current | 3,064 (82%) | 754 (80%) | 779 (85%) | 748 (83%) | 783 (82%) |  |
| **MET** | 1,448.16± (2,627.85) | 1,521.51± (2,877.68) | 1,475.76± (2,301.57) | 1,420.38± (2,658.60) | 1,374.93± (2,643.06) | 0.033 |
| **HbA1c** | 5.73± (1.07) | 5.83± (1.35) | 5.68± (0.93) | 5.73± (1.02) | 5.68± (0.92) | 0.106 |
| **TC** | 5.03± (1.06) | 4.98± (1.07) | 5.03± (1.02) | 5.07± (1.04) | 5.04± (1.11) | 0.066 |
| **HDL-C** | 1.40± (0.38) | 1.48± (0.39) | 1.41± (0.38) | 1.36± (0.37) | 1.34± (0.38) | <0.001 |
| **hsCRP** | 3.72± (6.71) | 3.08± (7.30) | 3.09± (5.28) | 3.74± (6.09) | 4.97± (7.71) | <0.001 |
| **eGFR** | 94.02± (17.95) | 92.87± (18.48) | 94.05± (17.30) | 94.06± (17.54) | 95.10± (18.41) | 0.241 |
| **UACR** | 28.29± (232.57) | 22.25± (136.25) | 25.59± (147.34) | 49.59± (416.66) | 15.71± (42.97) | 0.514 |
| **Antihypertensive drugs** |  |  |  |  |  | 0.141 |
| No | 2,744 (76%) | 716 (77%) | 691 (78%) | 648 (74%) | 689 (75%) |  |
| Yes | 1,087 (24%) | 259 (23%) | 250 (22%) | 279 (26%) | 299 (25%) |  |
| **Antihyperlipidemic drugs** |  |  |  |  |  | 0.013 |
| No | 2,865 (79%) | 770 (82%) | 731 (82%) | 659 (79%) | 705 (74%) |  |
| Yes | 966 (21%) | 205 (18%) | 210 (18%) | 268 (21%) | 283 (26%) |  |
| **Characteristic** | **Overall** | **D6D quartiles** |  |  |  | **p-value<sup>2</sup>** |
|  |  | **Q1** | **Q2** | **Q3** | **Q4** |  |
| **Diabetes** |  |  |  |  |  | 0.230 |
| No | 3,231 (86%) | 842 (87%) | 797 (86%) | 785 (88%) | 807 (84%) |  |
| Yes | 600 (14%) | 133 (13%) | 144 (14%) | 142 (12%) | 181 (16%) |  |
| **D5D** | 10.33± (2.81) | 12.53± (2.94) | 10.94± (2.21) | 9.80± (1.95) | 8.07± (1.90) | <0.001 |
| **SCD16** | 0.01± (0.01) | 0.01± (0.00) | 0.01± (0.00) | 0.02± (0.01) | 0.02± (0.01) | <0.001 |
| **SCD18** | 0.85± (0.11) | 0.83± (0.11) | 0.85± (0.10) | 0.85± (0.10) | 0.88± (0.10) | <0.001 |
| **Omega-3 index** | 4.28± (1.58) | 4.27± (1.93) | 4.32± (1.49) | 4.38± (1.54) | 4.15± (1.31) | 0.105 |
| **10-year PREVENT-HF risk** | 3.69± (5.01) | 3.47± (4.77) | 3.66± (5.03) | 3.74± (5.25) | 3.89± (4.97) | 0.032 |
| **10-year PREVENT-CVD risk** | 5.68± (6.82) | 5.40± (6.70) | 5.71± (6.97) | 5.64± (6.80) | 5.95± (6.82) | 0.024 |
| **10-year PREVENT-ASCVD risk** | 2.98± (3.49) | 2.80± (3.38) | 3.01± (3.59) | 2.98± (3.49) | 3.14± (3.49) | 0.008 |

<sup>1</sup>survey-weighted mean± (SD) for continuous variables; unweighted n (survey-weighted %) for categorical variables
<sup>2</sup>Design-based Kruskal–Wallis tests for continuous variables; Rao–Scott-adjusted Pearson χ<sup>2</sup> tests for categorical variables.
Abbreviations: ASCVD, atherosclerotic cardiovascular disease; BMI, body mass index; CVD, cardiovascular disease; D5D, delta-5 desaturase; D6D, delta-6 desaturase; DBP, diastolic blood pressure; eGFR, estimated glomerular filtration rate; HbA1c, glycated hemoglobin; HDL-C, high-density lipoprotein cholesterol; HF, heart failure; hsCRP, high-sensitivity C-reactive protein; MET, metabolic equivalent; NHANES, National Health and Nutrition Examination Survey; PIR, poverty-to-income ratio; PREVENT, Predicting Risk of Cardiovascular Disease EVENTs; Q1–Q4, quartiles from lowest to highest; SBP, systolic blood pressure; SCD16/SCD18, stearoyl-coenzyme A desaturase indices for 16- and 18-carbon fatty acids, respectively; SD, standard deviation; TC, total cholesterol; UACR, urinary albumin-to-creatinine ratio.

### Association between D6D and PREVENT-predicted HF risk

Higher ln(D6D) was associated with higher logit-transformed PREVENT-predicted 10-year HF risk in all three models (Table 2). The β coefficient per 1-unit increase in ln(D6D) was 0.43 (95% CI, 0.16-0.70; P=0.004) in the unadjusted model and 0.35 (95% CI, 0.24-0.46; P<0.001) after adjustment for age, sex, and race and ethnicity. In Model 3, which also included education, PIR, alcohol use, and ln(MET+1), the coefficient was 0.31 (95% CI, 0.19-0.42; P<0.001).

**Table 2.** Associations of the erythrocyte D6D index with predicted 10-year heart failure risk.

| **logit(10-year PREVENT-HF risk)** | **β** | **95% CI** | **p-value** | **β** | **95% CI** | **p-value** | **β** | **95% CI** | **p-value** |
|  | **Model 1** |  |  | **Model 2** |  |  | **Model 3** |  |  |
|---|---|---|---|---|---|---|---|---|---|
| ln(D6D) | 0.43 | 0.16, 0.70 | 0.004 | 0.35 | 0.24, 0.46 | <0.001 | 0.31 | 0.19, 0.42 | <0.001 |
| D6D Q1 | Ref |  |  | Ref |  |  | Ref |  |  |
| D6D Q2 | 0.06 | -0.08, 0.20 | 0.384 | 0.05 | -0.01, 0.11 | 0.121 | 0.05 | -0.01, 0.12 | 0.089 |
| D6D Q3 | 0.13 | -0.10, 0.35 | 0.256 | 0.14 | 0.07, 0.21 | 0.001 | 0.13 | 0.06, 0.20 | 0.001 |
| D6D Q4 | 0.23 | 0.09, 0.38 | 0.004 | 0.21 | 0.14, 0.28 | <0.001 | 0.18 | 0.11, 0.26 | <0.001 |
| P for trend |  |  | 0.011 |  |  | <0.001 |  |  | <0.001 |

Model 1: unadjusted.
Model 2: age, sex, and race and ethnicity.
Model 3: Model 2 plus education, poverty-to-income ratio, alcohol use, and ln(MET+1).
Abbreviations: CI, confidence interval; D6D, delta-6 desaturase; HF, heart failure; ln, natural logarithm; MET, metabolic equivalent; PREVENT, Predicting Risk of Cardiovascular Disease EVENTs; Q1–Q4, quartiles from lowest to highest; Ref, reference.

Compared with Q1, the Model 3 β coefficients were 0.05 (95% CI, -0.01 to 0.12; P=0.089) for Q2, 0.13 (95% CI, 0.06-0.20; P=0.001) for Q3, and 0.18 (95% CI, 0.11-0.26; P<0.001) for Q4. The trend across quartiles was significant (P for trend<0.001).

### Dose-response association

RCS analysis with Model 3 adjustment showed an increasing association between ln(D6D) and logit-transformed PREVENT-predicted 10-year HF risk (Figure 2). The overall association was significant (P for overall association<0.001), with no statistical evidence of nonlinearity (P for nonlinearity=0.514).

**Figure 2.**
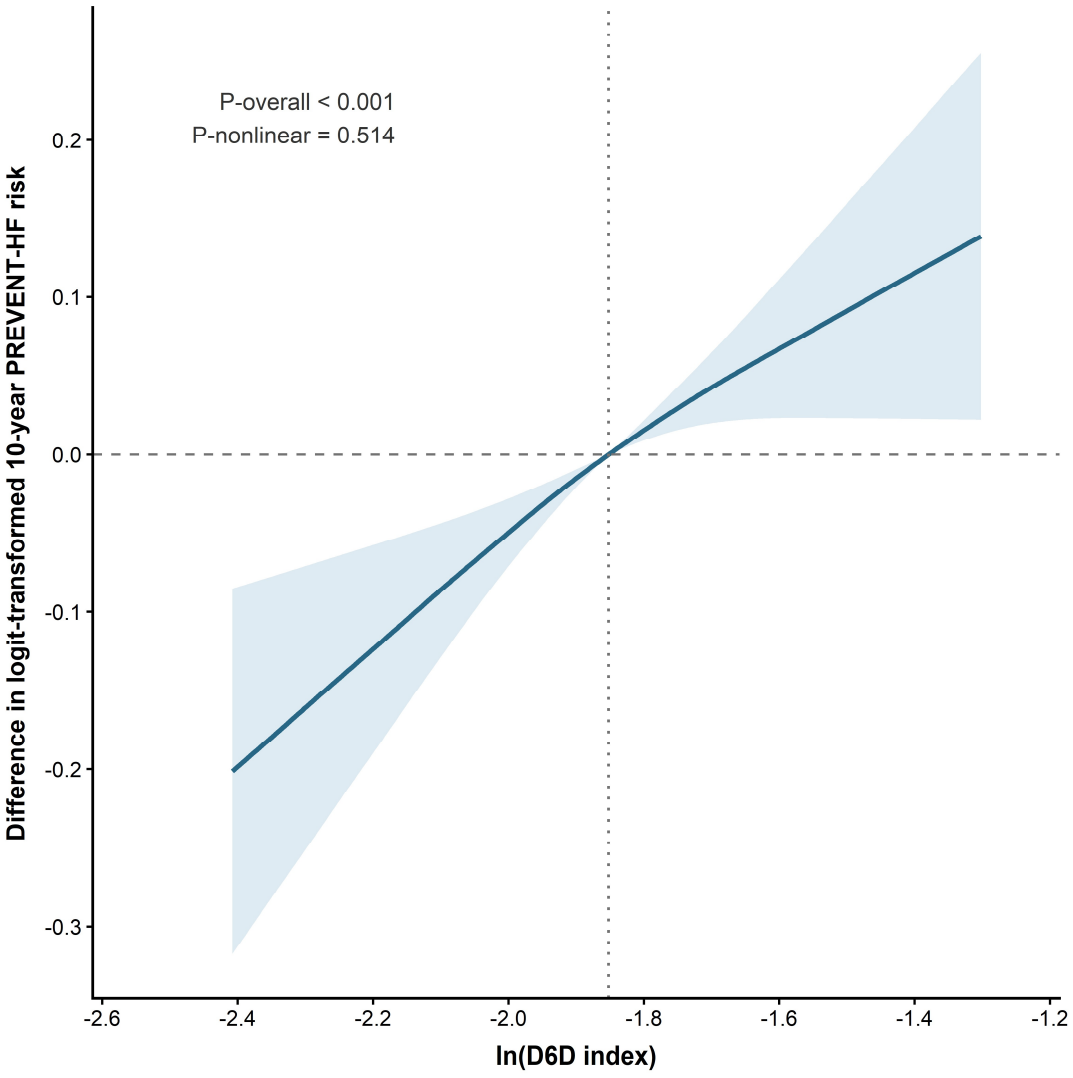
Restricted cubic spline for D6D index Abbreviations: D6D, delta-6 desaturase; HF, heart failure; ln, natural logarithm; MET, metabolic equivalent; PREVENT, Predicting Risk of Cardiovascular Disease EVENTs.

### Sensitivity analyses and secondary cardiovascular outcomes

The association between ln(D6D) and logit-transformed PREVENT-predicted 10-year HF risk remained positive in sensitivity analyses (Table 3). Additional adjustment for marital status yielded a β coefficient of 0.31 (95% CI, 0.19-0.42; P<0.001), and adjustment for smoking status yielded a coefficient of 0.27 (95% CI, 0.15-0.38; P<0.001). After additional adjustment for ln(hsCRP+1), the coefficient decreased to 0.14 (95% CI, 0.03-0.24; P=0.014).

**Table 3.**
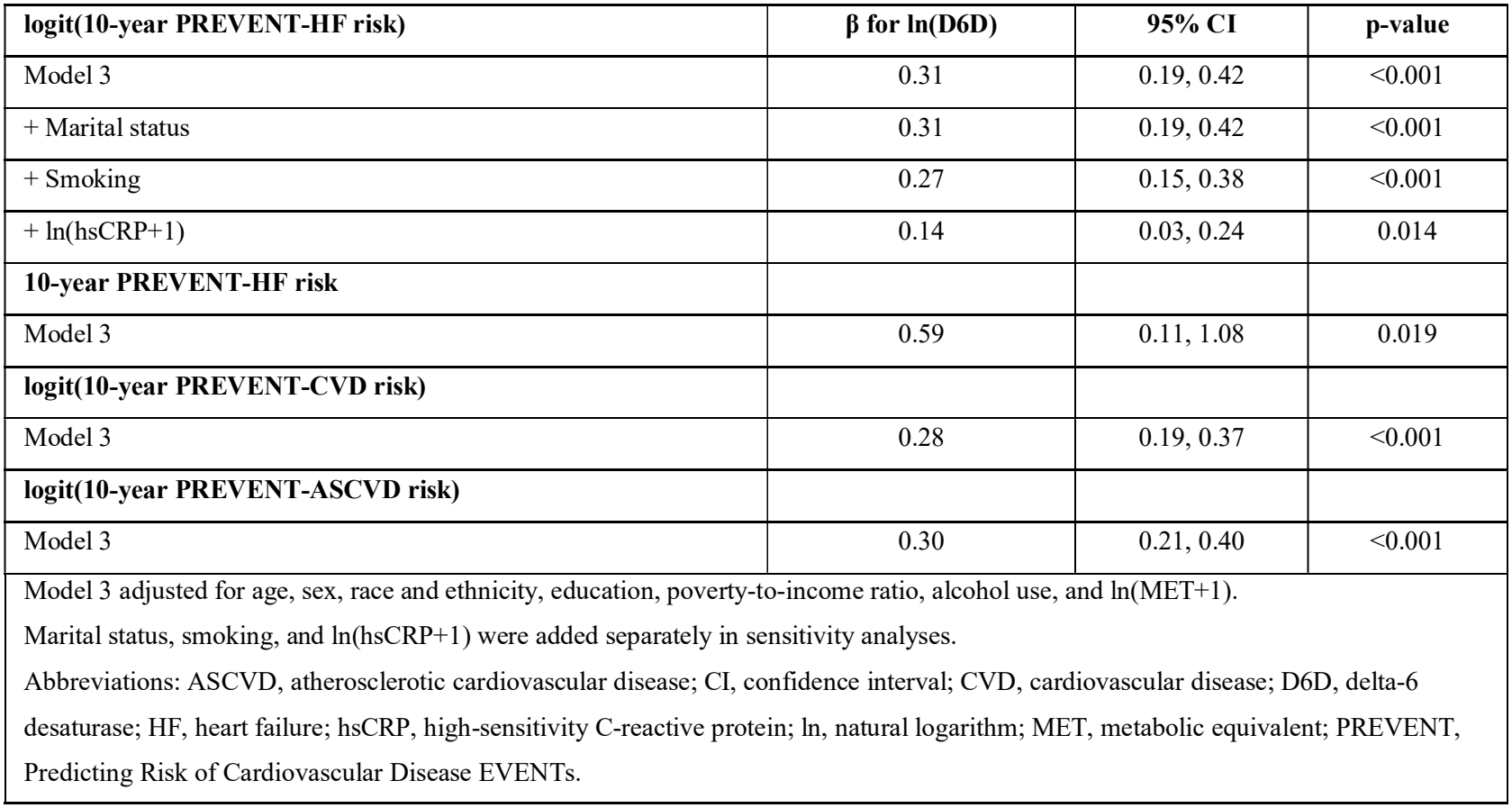
Sensitivity analyses and secondary cardiovascular outcomes.

On the untransformed PREVENT-predicted 10-year HF risk, each 1-unit increase in ln(D6D) was associated with a 0.59 percentage point higher predicted risk (95% CI, 0.11-1.08; P=0.019). The corresponding difference for Q4 versus Q1 was 0.32 percentage points (95% CI, 0.004-0.63; P=0.047), with a significant trend across quartiles (P for trend=0.025).

Higher ln(D6D) was also associated with higher logit-transformed predicted 10-year total CVD risk (β=0.28; 95% CI, 0.19-0.37; P<0.001) and ASCVD risk (β=0.30; 95% CI, 0.21-0.40; P<0.001) in Model 3. Quartile analyses showed the same direction of association, with P for trend<0.001 for both secondary outcomes.

Complete sensitivity and secondary outcome results are provided in Tables S1-S6.

### Component analysis of the D6D index

In models that examined each component separately with the Model 3 covariates, ln(DGLA) was positively associated with logit-transformed PREVENT-HF risk (β=0.17; 95% CI, 0.05-0.30; P=0.009), and ln(LA) was inversely associated with risk (β=-0.41; 95% CI, -0.71 to -0.11; P=0.010). Both associations remained significant in the mutually adjusted model: β=0.26 (95% CI, 0.14-0.38; P<0.001) for ln(DGLA) and β=-0.55 (95% CI, -0.84 to -0.26; P=0.001) for ln(LA) (Table 4).

**Table 4.** Component Analysis of the D6D Index.

| **logit(10-year PREVENT-HF risk)** | **β** | **95% CI** | **p-value** |
|  | **Model 3** |  |  |
|---|---|---|---|
| **Individual component models** |  |  |  |
| ln(DGLA) | 0.17 | 0.05, 0.30 | 0.009 |
| ln(LA) | -0.41 | -0.71, -0.11 | 0.010 |
| **Mutually adjusted component model** |  |  |  |
| ln(DGLA) | 0.26 | 0.14, 0.38 | <0.001 |
| ln(LA) | -0.55 | -0.84, -0.26 | 0.001 |

Model 3 adjusted for age, sex, race and ethnicity, education, poverty-to-income ratio, alcohol use, and ln(MET+1).
Individual-component models included one fatty acid; the mutually adjusted model included both.
Abbreviations: CI, confidence interval; DGLA, dihomo-γ-linolenic acid; HF, heart failure; LA, linoleic acid; ln, natural logarithm; MET, metabolic equivalent; PREVENT, Predicting Risk of Cardiovascular Disease EVENTs.

### Subgroup analyses

Positive associations between ln(D6D) and logit-transformed PREVENT-HF risk were observed across the examined age, sex, BMI, and diabetes subgroups (Figure 3). The estimated association was larger in women (β=0.44; 95% CI, 0.26-0.62) than in men (β=0.15; 95% CI, 0.01-0.29), with a nominally significant interaction by sex (P for interaction=0.033). Interactions by age (P=0.381), BMI (P=0.841), and diabetes status (P=0.554) were not statistically significant. We treated the sex interaction as exploratory because multiple subgroup comparisons were performed.

**Figure 3.**
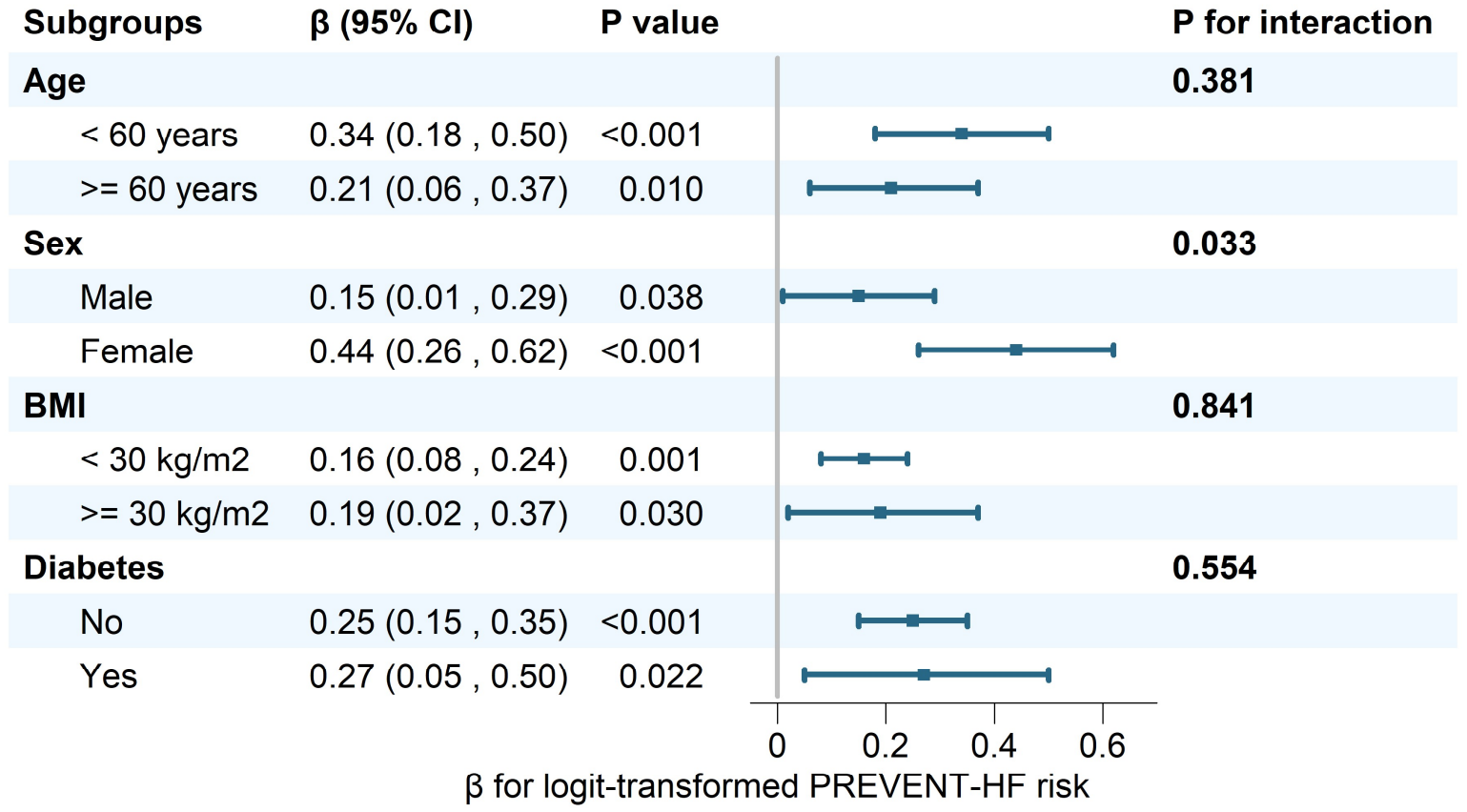
Subgroup Analyses Abbreviations: BMI, body mass index; CI, confidence interval; D6D, delta-6 desaturase; HF, heart failure; ln, natural logarithm; MET, metabolic equivalent; PREVENT, Predicting Risk of Cardiovascular Disease EVENTs.

### Exploratory analyses of secondary fatty acid indices

In Model 3, ln(SCD16) was positively associated with logit-transformed PREVENT-HF risk (β=0.34; 95% CI, 0.27-0.42), and the omega-3 index was inversely associated with risk (β=-0.05 per 1 percentage point increase; 95% CI, -0.06 to -0.03). Both associations remained significant after Benjamini-Hochberg correction across the four continuous secondary exposure tests (both FDR-adjusted P<0.001).

The inverse association for ln(D5D) was nominally significant (β=-0.11; P=0.046) but did not remain significant after correction (adjusted P=0.061). ln(SCD18) was not significantly associated with risk (β=-0.10; 95% CI, -0.38 to 0.18; P=0.449). Spline analyses for SCD16 and the omega-3 index showed significant overall associations (both P<0.001), with no statistical evidence of nonlinearity (P=0.680 and P=0.352, respectively). Regression results, multiplicity-adjusted P values, and spline plots are presented in Tables S7-S11 and Figures S2-S3.

### Exploratory mediation analysis

Exploratory mediation analysis identified a positive indirect association through ln(hsCRP+1) (Figure S4). The analysis did not fully account for survey strata and clustering, so we treated the findings as exploratory.

## Discussion

In this survey-weighted analysis of 3,831 US adults without prevalent CVD, a higher erythrocyte D6D index, defined as DGLA/LA, was associated with higher PREVENT-predicted 10-year HF risk. After adjustment for demographic, socioeconomic, and lifestyle characteristics, the coefficient for logit-transformed risk per 1-unit increase in ln(D6D) was 0.31 (95% CI, 0.19-0.42). There was no statistical evidence of nonlinearity on the analyzed scales. DGLA and LA had opposing associations with predicted risk, and additional adjustment for hsCRP attenuated the D6D association. These findings identify an erythrocyte fatty acid ratio associated with higher calculated HF risk and support further investigation of the metabolic processes represented by this ratio.

ARIC assessed plasma fatty acid profiles and desaturase indices in relation to incident HF, using DGLA/LA in phospholipids and γ-linolenic acid (GLA)/LA in cholesterol esters [9]. In 85 patients with stable systolic HF, those with metabolic syndrome had higher plasma phospholipid DGLA and DGLA/LA than those without metabolic syndrome [4]. The PHS found no clear associations between plasma n-6 fatty acids and incident HF [10]. A recent NHANES analysis also related erythrocyte fatty acid compositional patterns to CKM stage burden [11]. Our analysis extends this work to a predefined erythrocyte ratio and its individual components in relation to a calculated HF outcome in a nationally sampled population.

Warensjö et al. found positive associations of DGLA/LA in serum phospholipids and adipose tissue with BMI and insulin resistance [5]. In the Women’s Health Initiative Memory Study (WHIMS), a higher erythrocyte DGLA/LA ratio was associated with incident diabetes, although fatty acid estimates required reconstruction after degradation during storage [13]. In the Metabolic Syndrome in Men (METSIM) study, erythrocyte DGLA and DGLA/LA predicted worsening glycemia [6]. Other studies have linked estimated desaturase indices to anthropometric and lifestyle characteristics [14, 15]. The higher BMI, blood pressure, and hsCRP and lower HDL-C across D6D quartiles in our sample are consistent with these metabolic associations. DGLA/LA may mark an adverse metabolic state that contributes to higher calculated HF risk.

The fatty acid ratio is different from directly measured enzyme activity. D6D converts LA to GLA, which is subsequently elongated to DGLA. The DGLA/LA ratio therefore spans more than one enzymatic step [16]. Studies using GLA/LA, including the European Prospective Investigation into Cancer and Nutrition-Potsdam (EPIC-Potsdam), assess a related but different index [17]. A controlled dietary intervention showed that estimated desaturase indices can change with dietary fat composition [18]. Fatty acid desaturase (FADS) gene studies have linked genetic variation to fatty acid distributions and estimated desaturase activities [19, 20].

Indices measured in different serum lipid fractions and adipose tissue are also not uniformly interchangeable [5]. Erythrocyte DGLA/LA is an indirect marker of fatty acid metabolism; our measurements do not establish altered metabolic flux or myocardial D6D activity.

Higher DGLA and lower LA were each associated with higher predicted HF risk, and these opposing associations persisted in the mutually adjusted model. This suggests that variation in both components contributes to the ratio association. In pooled prospective studies, higher LA biomarkers were associated with lower cardiovascular and diabetes risk, consistent with the direction of our LA finding [12, 21]. However, the outcomes and lipid compartments in those studies differ from ours, and our component models cannot establish causal effects. Randomized trials also do not support a general increase in the assessed inflammatory markers with higher dietary LA intake [22]. The positive DGLA/LA association does not show that n-6 fatty acids as a class are harmful.

Le et al. identified altered myocardial PUFA product-to-precursor ratios in failing human hearts, with attenuation after ventricular unloading. In rat models, D6D inhibition attenuated hypertrophy, fibrosis, and contractile dysfunction and normalized mitochondrial cardiolipin composition [7]. Sparagna et al. observed depletion of cardiac tetralinoleoyl cardiolipin in human and experimental HF, with loss of this species accompanying reduced cytochrome oxidase activity in rats [23]. Human imaging findings are less consistent. A Multi-Ethnic Study of Atherosclerosis (MESA) analysis found no overall multivariable associations between plasma PUFAs and cardiac magnetic resonance imaging (MRI) measures, although some DHA associations emerged after sex stratification [24]. These findings support investigation of myocardial lipid remodeling.

Inflammation may help explain the association between fatty acid metabolism and calculated HF risk. Additional hsCRP adjustment reduced the D6D coefficient from 0.31 to 0.14, although the association remained nominally significant. A small Korean study using serum phospholipid DGLA/LA reported positive associations with C-reactive protein (CRP) and adverse metabolic characteristics [25]. A longitudinal study in men related estimated D6D to later CRP, but the association did not remain significant after further adjustment for insulin resistance [26]. Prospective MESA and Health, Aging, and Body Composition (Health ABC) analyses showed that associations with HF vary across inflammatory markers and adjustment models [27, 28]. The attenuation after hsCRP adjustment and the exploratory indirect association may reflect shared variation among lipid metabolism, adiposity, and inflammation.

The D6D association was larger in women than in men, with a nominal sex interaction of P=0.033. Because several subgroup comparisons were performed, this finding is exploratory. PREVENT uses sex-specific equations [2], so differences in how conventional risk factors contribute to the calculated outcome could influence the estimated association. WHIMS enrolled only women and METSIM only men; these cohorts provide evidence in distinct populations without directly testing sex differences [6, 13]. We found no statistically significant interaction by age, BMI, or diabetes. Confirmation of the sex finding requires a cohort with observed HF events and adequate power for prespecified interaction testing.

The secondary indices showed different patterns. SCD16 was positively associated with predicted HF risk after FDR correction, consistent with a modest association between the same plasma phospholipid ratio and incident HF in the PHS [29]. Prospective Chinese data also linked erythrocyte fatty acids in the de novo lipogenesis pathway to metabolic syndrome [30]. SCD18 was not significantly associated with risk in our analysis. This difference supports assessing the two SCD ratios and their lipid compartments separately [5]. The inverse D5D association did not remain significant after multiplicity correction (adjusted P=0.061). Although the Cardiovascular Registry Maastricht (CAREMA) study reported an inverse D5D association with coronary disease [31], genetic studies show the uncertainty of extrapolating across outcomes. In one Mendelian randomization study, the D5D association with HF in Europeans was nominal and did not reach the multiple testing threshold [32]. Linkage within FADS also complicates the separation of individual desaturase effects [33].

The inverse association of the omega-3 index with predicted HF risk remained significant after FDR correction. Its direction is consistent with prospective evidence for selected circulating omega-3 biomarkers in MESA, the Cardiovascular Health Study, and United Kingdom (UK) Biobank [34–36]. Those studies measured plasma biomarkers; our index combines erythrocyte EPA and DHA. Differences in the measured fatty acids, lipid compartments, and populations limit direct comparison.

Our outcome was calculated HF risk. PREVENT incorporates BMI, blood pressure, diabetes, kidney function, and other established risk factors [2]. Many of these variables were not added as covariates in our primary regression models, so the D6D association may reflect its relationship with the factors that generate the score and does not establish an effect independent of them. The associations with predicted total CVD and ASCVD risk suggest that the cardiometabolic pattern extends beyond HF. Although external validation supports PREVENT [3, 37], we did not assess its calibration in this NHANES sample or test added discrimination or clinical utility. In MESA and Rotterdam, metabolite associations with incident HF did not translate into improved PREVENT-HF C-statistics [38]. Prospective studies should establish whether D6D provides information beyond existing risk factors before its use in clinical risk assessment is proposed.

Our study used objective erythrocyte fatty acid measurements from a national probability survey, accounted for the sampling design in the primary analyses, and examined the ratio alongside its components. Continuous, quartile, spline, and sensitivity analyses assessed the association in different ways. The association persisted on the untransformed risk scale, although the adjusted Q4 versus Q1 difference was modest at 0.32 percentage points (95% CI, 0.004 to 0.63). The clinical relevance of this absolute difference needs further assessment.

The cross-sectional design precludes establishing temporal order, and the study had no incident HF events or cardiac imaging measurements. Diet, genotype, and other unmeasured determinants may contribute residual confounding. Fatty acids were expressed as percentages of total erythrocyte fatty acids, so component associations describe relative composition rather than absolute concentrations. Excluding participants with missing primary exposure or outcome data may have introduced selection bias. The single completed dataset generated by missForest did not propagate imputation uncertainty, including for secondary fatty acid variables. The limited survey design degrees of freedom and multiple exploratory analyses constrain precision and interpretation, particularly for subgroup and mediation findings.

Replication with repeated biomarker measurements and prospectively ascertained HF is needed. The direction and magnitude of biases arising from unmeasured confounding, selection, and imputation remain uncertain. Generalisability to adults outside the 30-79-year age range, institutionalized populations, individuals with prevalent CVD, and populations outside the United States remains uncertain.

## Conclusion

In this survey-weighted cross-sectional study of US adults without prevalent CVD, a higher erythrocyte D6D index (DGLA/LA) was associated with higher PREVENT-predicted 10-year HF risk. DGLA was positively associated with predicted risk, and LA was inversely associated. Additional adjustment for hsCRP attenuated the D6D association. Prospective studies with observed HF events are needed to determine whether erythrocyte DGLA/LA provides prognostic information beyond established risk factors.

## Data Availability

The source data and documentation are accessible through the NHANES website at https://www.cdc.gov/nchs/nhanes/.

## Abbreviations

AHA: American Heart Association;
ARIC: Atherosclerosis Risk in Communities;
ASCVD: atherosclerotic cardiovascular disease;
BMI: body mass index;
CAREMA: Cardiovascular Registry Maastricht;
CIs: confidence intervals;
CKM: cardiovascular-kidney-metabolic;
CRP: C-reactive protein;
CVD: cardiovascular disease;
D5D: delta-5 desaturase;
D6D: delta-6 desaturase;
DGLA: dihomo-γ-linolenic acid;
DHA: docosahexaenoic acid;
eGFR: estimated glomerular filtration rate;
EPA: eicosapentaenoic acid;
EPIC-Potsdam: European Prospective Investigation into Cancer and Nutrition-Potsdam;
FADS: fatty acid desaturase;
FDR: false discovery rate;
GLA: γ-linolenic acid;
HDL-C: high-density lipoprotein cholesterol;
Health ABC: Health, Aging, and Body Composition;
HF: heart failure;
hsCRP: high-sensitivity C-reactive protein;
LA: linoleic acid;
MESA: Multi-Ethnic Study of Atherosclerosis;
MET: metabolic equivalent;
METSIM: Metabolic Syndrome in Men;
MRI: magnetic resonance imaging;
PHS: Physicians’ Health Study;
PIR: poverty-to-income ratio;
PREVENT: Predicting Risk of Cardiovascular Disease EVENTs;
PUFAs: polyunsaturated fatty acids;
Q1-Q4: quartiles 1-4
RCS: restricted cubic splines;
SCD: stearoyl-coenzyme A desaturase;
SCD16: stearoyl-coenzyme A desaturase index for 16-carbon fatty acids;
SCD18: stearoyl-coenzyme A desaturase index for 18-carbon fatty acids;
SDs: standard deviations;
UK: United Kingdom;
US: United States;
WHIMS: Women’s Health Initiative Memory Study.

## Ethics and data availability

NHANES protocols were approved by the National Center for Health Statistics Ethics Review Board, and participants provided written informed consent. This study used publicly available, deidentified data. The source data and documentation are accessible through the NHANES website at https://www.cdc.gov/nchs/nhanes/.

## Author contributions

Conceptualization and study design: Bodong Yu, Ziqian Cheng and Ligang Ding. Initial drafting: Bodong Yu and Ziqian Cheng. Critical review for intellectual content: Guanzhi Chen, Qin Xu, Zhenhao Zhang and Ligang Ding. Statistical analysis: Bodong Yu, Ziqian Cheng, and Guanzhi Chen. Supervision: Ligang Ding.

